# Prevalence and correlates of perinatal psychological distress and birth-related trauma symptoms in Kaduna State, Nigeria: a mixed-methods cross-sectional study

**DOI:** 10.64898/2026.12.22.26371214

**Authors:** Joseph O. Ike, Bukar Baba Alhaji, Aishatu Yusha’u Armiya’u, Omolara Ibinola Iko, Amina Lami Aliyu, Yusuf Lawal Dauda, Abubakar Sadiq Idris, Nafisat Hayatudeen, Bello Jamoh, Aisha A. Sadiq

## Abstract

Perinatal mental disorders are a leading cause of maternal morbidity in low- and middle-income countries, yet community-based evidence from northern Nigeria is scarce and birth-related psychological trauma is rarely measured. We assessed the prevalence and correlates of perinatal psychological distress and birth-related trauma symptoms in Kaduna State, Nigeria, to inform the integration of maternal mental health into primary health care.

We conducted a mixed-methods cross-sectional study in October 2025 among 1,888 women aged 15 to 49 years who were pregnant or within 24 months of a birth or pregnancy loss, in 45 wards of nine Local Government Areas across the state’s three senatorial zones.

Psychological distress was measured with the 28-item General Health Questionnaire (binary scoring; probable case at a score of 5 or more), birth-related trauma symptoms with a five-item screen structured on the City Birth Trauma Scale, and perceived social support with the Multidimensional Scale of Perceived Social Support. Household wealth quintiles were derived from an asset index. Eighteen focus group discussions provided context. Among the 1,789 women with complete data, 10.6% (95% confidence interval [CI] 9.3 to 12.1) were probable cases. Prevalence was 20.0% in the southern zone, 7.3% in the central zone and 4.0% in the northern zone (χ² = 88.6, p < 0.001), and 13.8% in rural compared with 6.7% in urban Local Government Areas (odds ratio 2.23, 95% CI 1.60 to 3.10). Probable-case status was also associated with household wealth quintile (χ² = 74.57, p < 0.001), a previous mental health diagnosis, the number of previous pregnancy losses, education and mode of delivery. Distress scores rose with birth trauma scores (r = 0.268) and fell with perceived social support (r = −0.197; both p < 0.001). Between 2.9% and 3.3% of women reported frequent symptoms in each birth trauma domain. The northern zone had the least distress and the highest perceived support, although 57% of its respondents were in the two poorest wealth quintiles. Focus group participants described distress mainly through bodily symptoms, poor sleep and irritability; linked it to household workload, childcare and, in some southern and rural groups, marital neglect and domestic violence; and identified family and spousal support as the main buffers.

About one in ten pregnant and recently delivered women in the surveyed areas of Kaduna State screened positive for psychological distress, with a fivefold difference between senatorial zones. Routine screening within antenatal and postnatal care by trained primary care workers, prioritised to high-burden areas and paired with family-centred support and attention to the birth experience, is a proportionate response. The associations reported are unadjusted and cross-sectional, and should be confirmed in multivariable and longitudinal analyses.

## Introduction

Pregnancy and the period after childbirth are times of heightened risk for mental ill health. The World Health Organization (WHO) estimates that about 10% of pregnant women and 13% of women who have recently given birth experience a mental disorder, mainly depression [1]. The burden is greater in poorer settings: a systematic review of studies from low- and lower-middle-income countries put the prevalence of common perinatal mental disorders at 15.6% during pregnancy and 19.8% after birth [2], and a global synthesis estimated that about 17% of postpartum women have depression [3]. Untreated maternal distress harms women directly and is associated with poorer growth, health and development in their children [4].

Nigeria has one of the largest annual birth cohorts in the world [5], so even modest prevalence translates into a large number of affected women. The Nigerian evidence is substantial but uneven. A systematic review identified 34 studies of maternal mental health published between 1999 and 2019 [6], and much of the primary evidence comes from women attending health facilities, mostly in the south of the country. In a clinic cohort screened with the 28-item General Health Questionnaire (GHQ-28) and assessed by psychiatric interview, about 30% of women were cases in pregnancy and about 14% six to eight weeks after delivery [7]. Among mothers attending primary care immunisation clinics in Lagos, 35.6% screened positive for postpartum depression [8], and 21.8% of women attending a tertiary hospital in Jos met criteria for it [9]. Community-based data from the northern states remain scarce. Psychological trauma related to childbirth has received even less attention: one study in south-west Nigeria found post-traumatic stress disorder in 5.9% of women six weeks after birth [10], close to the pooled estimate of 4.0% from community samples internationally [11], but we are not aware of any estimate from northern Nigeria.

The policy environment now favours action. The National Mental Health Act, 2021, signed into law in January 2023, replaced colonial-era lunacy legislation and provides for mental health care to be integrated into general health services [12]. Kaduna State enacted its own Mental Health Law in September 2025 [13]. WHO guidance sets out how perinatal mental health care can be built into maternal and child health services [14], the WHO Mental Health Gap Action Programme (mhGAP) provides protocols for non-specialist workers [15], and a cluster-randomised trial in Nigerian primary maternal care has shown that such workers can deliver effective care for perinatal depression [16]. What state planners lack is local information on how much distress there is, where it is concentrated and which women carry most of it.

We therefore carried out a mixed-methods assessment across the three senatorial zones of Kaduna State. Our objectives were to estimate the prevalence of probable psychological distress among pregnant and recently delivered women; to describe how it varies by zone, residence, socioeconomic position and reproductive history; to measure birth-related trauma symptoms and perceived social support and their relationship with distress; and to explore how women themselves describe and explain distress in the perinatal period. To our knowledge, these are the first community-based estimates covering all three zones of the state.

## Materials and methods

### Study design and setting

This was a mixed-methods cross-sectional study comprising a questionnaire survey and focus group discussions. It was carried out in Kaduna State, north-west Nigeria, whose 23 Local Government Areas (LGAs) are grouped into three senatorial zones: Zone 1 (northern), Zone 2 (central) and Zone 3 (southern). The study was implemented by the Kaduna State Substance Abuse and Mental Health Services Agency (KADSAMHSA), the successor to the Kaduna State Bureau for Substance Abuse Prevention and Treatment, in collaboration with the Kaduna State Bureau of Statistics. Reporting follows the Strengthening the Reporting of Observational Studies in Epidemiology (STROBE) statement [17]; the completed checklist is provided as S1 Checklist.

### Participants

Women were eligible if they were aged 15 to 49 years, lived in a study LGA, and were pregnant or had given birth or experienced a pregnancy loss in the preceding 24 months. We refer to this period as the perinatal period throughout.

### Sampling and recruitment

Sampling was stratified by senatorial zone, and three LGAs were purposively selected in each zone: Zaria, Ikara and Kudan in Zone 1; Chikun, Igabi and Kaduna North in Zone 2; and Jema’a, Kachia and Kagarko in Zone 3. For analysis, Ikara, Kudan, Kachia and Kagarko were classified as rural and the other five LGAs as urban. Fieldwork covered 45 wards in the nine LGAs. Recruitment was linked to primary health care facilities: within each ward, households in the facility catchment area were selected at random, and eligible women in selected households were invited to take part, with support from primary health care workers and community leaders. Participation was voluntary. Trained interviewers administered a structured questionnaire face to face between 6 and 13 October 2025.

### Study size

The study size was set by the fieldwork resources available for the survey rather than by a formal calculation in advance. For the 1,789 women in the analytic sample, the 95% confidence interval (CI) around the observed prevalence of 10.6% has a half-width of 1.4 percentage points, or about 2.0 percentage points allowing for a design effect of 2, which is adequate precision for state-level planning. Women who declined to take part were not systematically recorded, so a response rate could not be calculated.

### Measures

Psychological distress was measured with the GHQ-28 [18], which covers somatic symptoms, anxiety and insomnia, social dysfunction and severe depression. Each item was scored 0-0-1-1 (binary scoring), giving a total from 0 to 28. Women scoring 5 or more were classified as probable cases, the threshold proposed for the GHQ-28 by its developers [19]. The GHQ-28 has been validated against clinical interview among Nigerian antenatal women [20] and used in Nigerian perinatal research [7].

Birth-related trauma symptoms were assessed with a five-item screen, referred to here as the BiTS. Its structure is that of the City Birth Trauma Scale short form (City BiTS-SF) [21], a brief version of the City Birth Trauma Scale [22] validated among postpartum women in 31 countries: one item on whether the birth was experienced as traumatic (birth stressor) and one item each on re-experiencing, avoidance, negative cognitions and mood, and hyperarousal. Each item was rated never (1), sometimes (2) or often (3), giving a total score from 5 to 15. A rating of often was taken to indicate moderate-to-high symptoms in that domain.

Perceived social support was measured with the 12-item Multidimensional Scale of Perceived Social Support (MSPSS) [23]. Items are rated from 1 to 7 and were summed to a total from 12 to 84, with higher scores indicating more support.

Household socioeconomic position was summarised with an asset-based wealth index [24]. Indicators of household assets and amenities (television, electric iron, fan, refrigerator, generator, watch, electricity supply, a bank account, and dwelling and cooking arrangements) were coded as binary variables and entered into a principal component analysis. Scores on the first component were divided into quintiles, from poorest to richest. The questionnaire also recorded age, education, marital status, gravidity, parity, number of previous pregnancy losses, mode of delivery, and any previous mental health diagnosis or treatment.

### Qualitative component

Eighteen focus group discussions were held in rural and urban study LGAs across the three zones. Each group had 8 to 10 participants, about 150 to 170 women in all. Participants were pregnant women or mothers within 24 months of delivery, recruited through primary health care facilities, community health workers and women’s community networks. Sampling was purposive, to include women from urban and rural communities, different socioeconomic levels and different parities. Trained facilitators used a semi-structured guide covering perceptions of maternal mental health, cultural interpretations of emotional distress, sources of stress during pregnancy and after birth, and available social support. Discussions were held in local languages, audio-recorded with consent, transcribed and translated into English. The qualitative component was designed to give context to the survey findings. Transcripts were analysed thematically, with the topics of the discussion guide as the initial framework, and themes were summarised by zone and by rural or urban setting.

### Analysis

Quantitative data were analysed in Stata version 15 (StataCorp, College Station, TX, USA). Continuous variables are summarised as means and standard deviations (SD) and categorical variables as counts and percentages. Prevalence of probable distress is reported for the women with complete data on zone, residence and education (complete-case analysis), with Wilson 95% CIs. Differences in prevalence by zone and by residence were tested with Pearson’s chi-squared test and expressed as crude odds ratios (OR) with Woolf 95% CIs, calculated from the group sizes and proportions. Associations between probable-case status and other categorical characteristics were tested with Pearson’s chi-squared test. Relationships between GHQ-28, BiTS and MSPSS total scores were assessed with Pearson’s correlation coefficient in all women with data, with 95% CIs based on Fisher’s z transformation. Tests were two-sided with significance set at p < 0.05. Analyses were unweighted and did not account for clustering, and all associations are unadjusted.

Survey and focus group findings were integrated at the interpretation stage and are presented side by side in a joint display.

### Ethics statement

The study was approved by the Health Research Ethics Committee of the Kaduna State Ministry of Health (approval reference MOH/ADM/744/VOL.1/1110096; committee registration NHREC/17/03/2018) on 6 October 2025, following expedited review of the protocol, consent forms and participant information materials. Because many women in the study communities have limited literacy, informed consent was obtained verbally.

Interviewers and facilitators explained the study to each woman, answered her questions and recorded her consent on the approved consent form before the interview or discussion began; focus group participants also consented to audio-recording. The committee approved these consent procedures. Participants aged 15 to 17 years were all pregnant or already mothers; they were treated as emancipated minors, in line with Nigerian ethical guidance on adolescents’ participation in research [25], and gave consent themselves. No names or other personal identifiers were entered into the analysis dataset.

## Results

### Participants

Of the 1,888 women interviewed, 1,789 (94.8%) had complete data on zone, residence and education and form the analytic sample for prevalence estimates. Their mean age was 28.91 years (SD 6.90). A little over half lived in rural LGAs and one in six had no formal education (Table 1). The mean MSPSS total was 53.72 (SD 10.19) out of 84, in the moderate range of perceived support.

**Table 1.** Characteristics of the women surveyed.

| **Characteristic** | **n** | **% or mean (SD)** |
|---|---|---|
| Age in years, mean (SD) |  | 28.91 (6.90) |
| **Senatorial zone** |  |  |
| Zone 1 (northern) | 539 | 30.1 |
| Zone 2 (central) | 644 | 36.0 |
| Zone 3 (southern) | 606 | 33.9 |
| **Residence** |  |  |
| Rural | 986 | 55.1 |
| Urban | 803 | 44.9 |
| **Education** |  |  |
| No formal education | 310 | 17.3 |
| Primary | 470 | 26.3 |
| **Characteristic** | **n** | **% or mean (SD)** |
| Secondary | 758 | 42.4 |
| Tertiary | 251 | 14.0 |
| **Wealth quintile** |  |  |
| Poorest | 383 | 20.4 |
| Poor | 374 | 19.9 |
| Middle | 368 | 19.6 |
| Rich | 380 | 20.3 |
| Richest | 370 | 19.7 |
| **Scale scores** |  |  |
| MSPSS total (12 to 84), mean (SD) |  | 53.72 (10.19) |
| BiTS total (5 to 15), mean (SD) |  | 6.91 (2.30) |

Percentages are of women with data for that characteristic: 1,789 for zone, residence and education and 1,875 for wealth quintile. Age and scale scores are for all women with data on the measure. MSPSS, Multidimensional Scale of Perceived Social Support; BiTS, five-item birth trauma screen; SD, standard deviation.

### Prevalence and distribution of psychological distress

Among the 1,789 women in the analytic sample, 10.6% (95% CI 9.3 to 12.1) were probable cases, and the mean GHQ-28 score was 2.19 (SD 4.88). Prevalence differed sharply between zones (χ² = 88.6, df = 2, p < 0.001; Table 2, Fig 1). One woman in five in Zone 3 was a probable case (20.0%), against 7.3% in Zone 2 and 4.0% in Zone 1. Compared with Zone 1, the odds of being a probable case were six times as high in Zone 3 (OR 6.00, 95% CI 3.73 to 9.64) and about twice as high in Zone 2 (OR 1.89, 95% CI 1.12 to 3.19). The mean score in Zone 3 (4.05) was more than four times that in Zone 1 (0.87).

**Fig 1.**
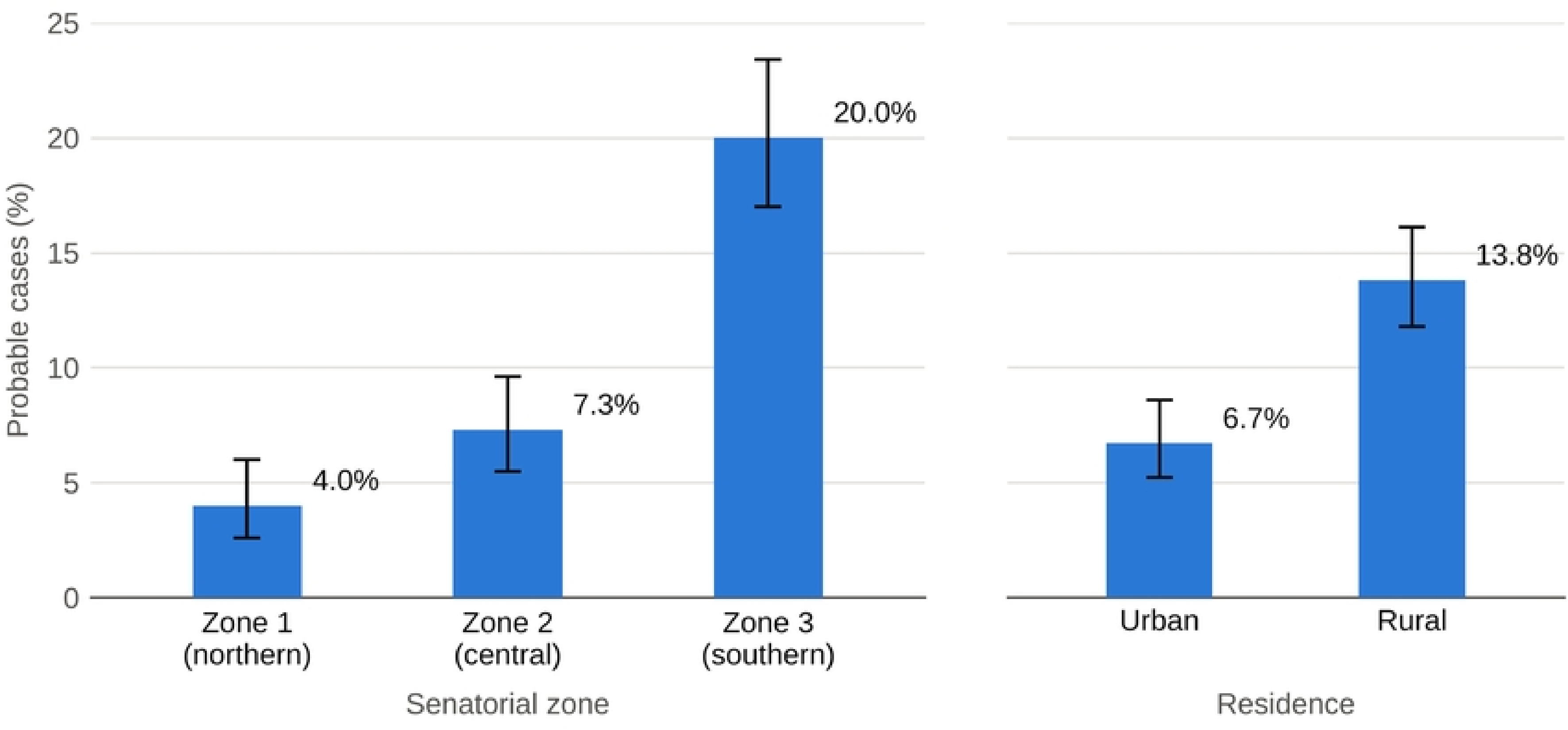
Probable psychological distress by senatorial zone and by residence. Bars show the percentage of women scoring 5 or more on the 28-item General Health Questionnaire in each senatorial zone (left) and in rural and urban Local Government Areas (right), Kaduna State, October 2025 (n = 1,789); whiskers show 95% confidence intervals. Group sizes are given in Table 2.

**Table 2.** Psychological distress and perceived social support by senatorial zone and residence.

| **Group** | **n** | **GHQ-28 score, mean (SD)** | **Probable cases, % (95% CI)** | **Crude OR (95% CI)** | **MSPSS score, mean (SD)** |
|---|---|---|---|---|---|
| **Senatorial zone** |  |  |  |  |  |
| Zone 1 (northern) | 539 | 0.87 (2.85) | 4.0 (2.6 to 6.0) | 1.00 (reference) | 56.19 (10.14) |
| Zone 2 (central) | 644 | 1.53 (3.10) | 7.3 (5.5 to 9.6) | 1.89 (1.12 to 3.19) | 51.72 (9.99) |
| Zone 3 (southern) | 606 | 4.05 (6.88) | 20.0 (17.0 to 23.4) | 6.00 (3.73 to 9.64) | 52.92 (10.35) |
| **Residence** |  |  |  |  |  |
| Urban | 803 | 1.48 (3.14) | 6.7 (5.2 to 8.6) | 1.00 (reference) | 52.00 (9.47) |
| Rural | 986 | 2.77 (5.87) | 13.8 (11.8 to 16.1) | 2.23 (1.60 to 3.10) | 55.40 (8.85) |
| **All women** | 1,789 | 2.19 (4.88) | 10.6 (9.3 to 12.1) |  |  |

Probable cases are women scoring 5 or more on the GHQ-28. GHQ-28, 28-item General Health Questionnaire; MSPSS, Multidimensional Scale of Perceived Social Support; SD, standard deviation; CI, confidence interval; OR, odds ratio.

Rural women were about twice as likely as urban women to be probable cases: 13.8% compared with 6.7% (OR 2.23, 95% CI 1.60 to 3.10; χ² = 23.5, p < 0.001). Their mean GHQ-28 score was also higher (2.77 compared with 1.48), even though they reported more social support than urban women (Table 2).

The zones differed in wealth as well as in distress, but the two did not move together in a simple way (Table 3). Zone 2 was the most advantaged, with two thirds of its respondents in the two richest quintiles. Zone 3 had the largest share of women in the poorest quintile (33.7%) and the most distress. Zone 1, however, had the largest share in the two poorest quintiles combined (57.0%) and yet the least distress and the highest perceived social support (mean MSPSS 56.19).

**Table 3.** Distribution of household wealth quintiles within each senatorial zone.

| **Senatorial zone** | **Poorest, %** | **Poor, %** | **Middle, %** | **Rich, %** | **Richest, %** |
|---|---|---|---|---|---|
| Zone 1 (northern) | 22.8 | 34.2 | 16.7 | 10.4 | 14.2 |
| **Senatorial zone** | **Poorest, %** | **Poor, %** | **Middle, %** | **Rich, %** | **Richest, %** |
| Zone 2 (central) | 5.3 | 9.3 | 18.5 | 33.4 | 33.2 |
| Zone 3 (southern) | 33.7 | 16.0 | 23.4 | 16.2 | 10.7 |

Quintiles were defined on the whole sample. Row totals may fall slightly short of 100% because of rounding and missing values.

### Characteristics associated with distress

Besides zone and residence, probable-case status was associated with every characteristic for which a test is reported (Table 4). The strongest association was with household wealth quintile, followed by a previous mental health diagnosis and the number of previous pregnancy losses; the associations with education and with mode of delivery were weaker.

**Table 4.**
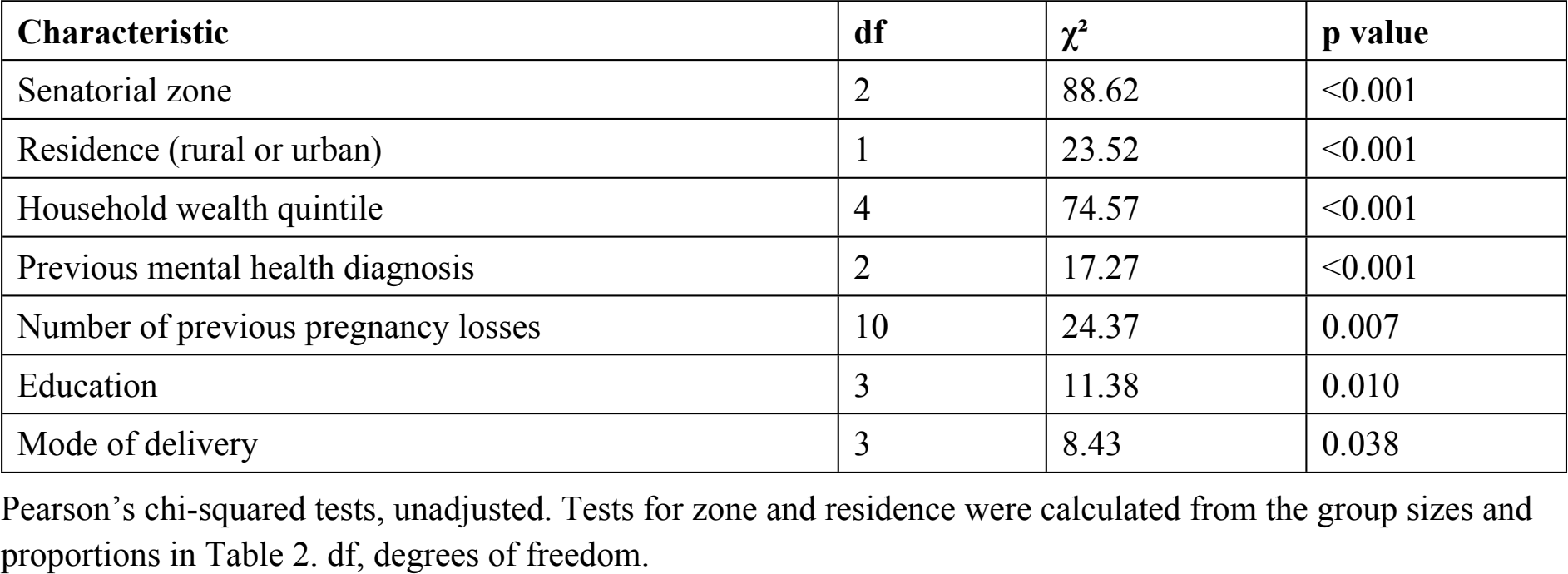
Associations between probable-case status and women’s characteristics.

Distress was lower where perceived support was higher: GHQ-28 and MSPSS scores were negatively correlated (r = −0.197, 95% CI −0.240 to −0.153, p < 0.001). The relationship was modest, accounting for about 4% of the variance in distress scores.

### Birth-related psychological trauma

The mean BiTS total score was 6.91 (SD 2.30) on the 5 to 15 scale. Among the 1,875 women with item-level data, between 2.9% and 3.3% rated each domain as occurring often, about one woman in 30 (Table 5). Women with higher birth trauma scores had higher distress scores (r = 0.268, 95% CI 0.226 to 0.309, p < 0.001). Birth trauma scores were also weakly and positively correlated with perceived social support (r = 0.131, 95% CI 0.086 to 0.175, p < 0.001).

**Table 5.** Women reporting frequent birth-related trauma symptoms, by domain.

| **Birth trauma domain** | **n / N** | **%** |
|---|---|---|
| Birth experienced as traumatic (stressor) | 62 / 1,875 | 3.31 |
| Re-experiencing | 59 / 1,875 | 3.15 |
| Avoidance | 56 / 1,875 | 2.99 |
| Negative cognitions and mood | 55 / 1,875 | 2.93 |
| Hyperarousal | 57 / 1,875 | 3.04 |

Women who rated the item for that domain as occurring often (the highest of three response options) on the five-item birth trauma screen.

### Qualitative findings

Four themes ran through the focus group discussions. The first was that distress was expressed through the body and through sleep. Women spoke of aches, weakness, fever and nausea, of difficulty sleeping and of irritability. In Zone 3, such symptoms were widely regarded as a normal part of pregnancy and early motherhood.

The second theme was strain within the household. Rural participants described the difficulty of keeping up household chores alongside childcare, and women in Zone 3 described emotional strain from childcare in particular. In some rural and Zone 3 groups, women also identified marital neglect and domestic violence as sources of distress. Urban participants described pressure to perform and criticism from others, and groups in Zone 2 spoke of high expectations of how well a woman should run her household.

The third theme was family support and its limits. Rural groups described a stronger reliance on relatives, and support from husbands was described as an important buffer against distress. In Zone 1, family support was consistently emphasised, and criticism from others was described as balanced by the understanding of relatives. In Zone 3, family networks were described as strong but overstretched.

The fourth theme concerned services. Rural women reported limited access to specialised help for maternal mental health. Urban women described better access to health facilities and somewhat greater awareness of maternal wellbeing, and women in Zone 2 stressed the importance of respectful maternity care. Across groups, women called for better psychological support during pregnancy and after birth.

Table 6 sets the survey and focus group findings side by side.

**Table 6.** Joint display of survey and focus group findings, with implications for services.

| **Topic** | **Survey finding** | **Focus group finding** | **Implication for services** |
|---|---|---|---|
| Where distress is concentrated | Probable cases: 20.0% in Zone 3, 7.3% in Zone 2 and 4.0% in Zone 1; 13.8% rural and 6.7% urban. | Zone 3 groups treated bodily symptoms as normal and described overstretched family networks; rural groups reported limited access to specialised help. | Give priority to Zone 3 and rural facilities when deploying screening, training and supervision. |
| Social and spousal support | Distress fell as perceived support rose (r = −0.197). Zone 1 had the highest support and the lowest distress despite widespread poverty. | Family support was consistently emphasised in Zone 1; husbands’ support was described as a buffer, and marital neglect and domestic violence as sources of distress. | Add family and male-partner components, such as mother groups, couple counselling and screening for domestic violence, to clinical care. |
| Birth experience | About 3% reported frequent symptoms in each birth trauma domain; trauma and distress scores were correlated (r = 0.268). | Women in Zone 2 stressed respectful maternity care. | Ask about the birth experience at postnatal contacts and strengthen respectful maternity care. |
| How distress presents | Not analysed separately in the survey. | Distress was commonly voiced as aches, weakness, poor sleep and irritability, and in Zone 3 these were seen as normal. | Train primary care workers to ask about mood when women present with bodily or sleep complaints. |
| Socioeconomic position | Probable-case status was strongly associated with wealth quintile (χ<sup>2</sup> = 74.57, p < 0.001). | Women described the strain of combining household work with childcare. | Link maternal mental health care with social support for the poorest households. |

Survey associations are unadjusted. Zone 1, northern; Zone 2, central; Zone 3, southern.

## Discussion

In this survey of pregnant and recently delivered women in nine LGAs of Kaduna State, about one in ten screened positive for psychological distress. The burden was far from even. It was five times higher in the southern zone than in the northern zone, about twice as high in rural as in urban LGAs, and strongly patterned by household wealth. Around one woman in 30 reported frequent symptoms in each domain of birth-related trauma, and distress was greater among women with more trauma symptoms and less perceived support.

### Comparison with other studies

The overall prevalence is somewhat lower than the 14% of women identified as cases six to eight weeks after delivery in an earlier Nigerian clinic cohort that used the same questionnaire [7], and lower than pooled estimates for common perinatal mental disorders in low- and lower-middle-income countries [2]. It is well below the 21.8% and 35.6% reported for postpartum depression among women attending facilities in Jos and Lagos [8,9]. Those studies recruited clinic attenders, often at a single point after birth, and the Jos and Lagos studies used depression-specific scales; we used a general measure of distress in a community sample spanning pregnancy and the two years after birth. Interviewer administration may also have led some women to under-report stigmatised symptoms. The proportion of women reporting frequent birth trauma symptoms is of the same order as estimates of childbirth-related post-traumatic stress disorder in Ilesa (5.9%) [10] and in community samples elsewhere (4.0%) [11], although our screen counts symptoms in single domains and is not a diagnosis.

### Interpreting the geographic and social pattern

Household wealth showed a strong association with distress, in line with the international evidence that socioeconomic disadvantage is a leading risk factor for perinatal mental disorders [2,4]. Poverty does not, however, account for the differences between zones on its own. The northern zone had the largest share of women in the two poorest quintiles and the least distress, while the central zone was the wealthiest and had nearly twice the northern zone’s prevalence. What distinguished the northern zone was the highest level of perceived social support, and its focus groups consistently emphasised family support. In the southern zone, by contrast, women described family networks as overstretched, and in some southern and rural groups women spoke of marital neglect and domestic violence. These observations fit the negative correlation between support and distress in the survey, and together they suggest that the quality of family and marital relationships modifies the effect of material hardship.

That interpretation needs caution. The correlation between support and distress was modest, and rural women reported both more support and more distress than urban women, so support is plainly not the whole explanation. Other influences that we did not measure may differ between zones, including insecurity, access to services and the way symptoms are expressed and reported in different languages and communities. Because the analysis is unadjusted, we cannot say how far the excess of distress in rural areas and in the southern zone is explained by wealth, education or reproductive history. A multivariable analysis that accounts for the clustered design is the necessary next step.

The associations with previous pregnancy loss and with a previous mental health diagnosis identify groups of women who could be asked about their mental health as a matter of routine. The association between birth trauma symptoms and distress, alongside the emphasis that women placed on respectful care, points to the quality of the birth experience as a mental health issue as well as an obstetric one.

The qualitative findings have a practical implication for case finding. Women commonly described distress through bodily symptoms, poor sleep and irritability, and in the zone with the highest burden these were regarded as normal. Women with significant distress may therefore present with physical complaints, or not present at all, unless health workers ask about mood directly.

### Implications for policy and practice

The findings support integrating maternal mental health care into routine antenatal and postnatal services in primary health care, as WHO recommends [14] and in line with the direction set by national and state legislation [12,13]. Screening and first-line care can be delivered by midwives and community health extension workers trained with mhGAP protocols [15]. In Nigeria, primary maternal care providers have delivered structured care for perinatal depression with recovery in about two thirds of women by six months after birth [16], and a psychological intervention delivered by community health workers reduced maternal depression in rural Pakistan [26].

Three features of our data should shape how this is done in Kaduna State. First, resources should follow the burden: Zone 3 and rural facilities warrant priority in training, supervision and referral support. Second, care should work with the family as well as the individual woman, through mother groups, family and couple counselling and the engagement of husbands, together with routine enquiry about domestic violence, since support was associated with less distress and women described both the value of spousal support and the harm of marital neglect and violence. Third, postnatal contacts should include questions about the birth experience, alongside efforts to strengthen respectful maternity care.

Financing maternal mental health screening and care through the state contributory health insurance scheme would place it on the same footing as other maternal health services, and because distress was concentrated in the poorest households, links to social support for those households also deserve consideration.

### Strengths and limitations

The study has several strengths. It recruited women in their communities, in rural and urban LGAs of all three senatorial zones, where many earlier Nigerian studies recruited clinic attenders. The sample was large. Distress, birth-related trauma and social support were measured together with a household wealth index, and focus group discussions allowed the survey findings to be interpreted in the light of women’s own accounts. The work was led by the state agencies responsible for acting on it.

The limitations are substantial. The design is cross-sectional and the associations are unadjusted, so they may reflect confounding and cannot be read as causal. The LGAs were selected purposively and the analysis was unweighted and did not account for clustering; the estimates therefore describe the women surveyed in nine of the state’s 23 LGAs and are not weighted state-wide estimates, and the p values and confidence intervals are likely to overstate precision. The study size was not determined by a formal calculation, refusals were not recorded, so non-response bias cannot be assessed, and 99 women (5.2%) were excluded from the prevalence analysis because of missing data. The GHQ-28 is a screening instrument and does not establish a diagnosis; it was administered by interviewers, which may have led to under-reporting, and differences between zones may partly reflect differences in how questions were understood or answered. Pregnant women and women up to 24 months after birth or loss were analysed together, so we cannot describe how distress varies across the perinatal period. The birth trauma screen shares the structure of the City BiTS-SF but was rated on a three-point frequency scale and has not been validated in Nigeria; future surveys should use the validated short form and its scoring. Some chi-squared tests, notably that for the number of previous pregnancy losses, involved categories with few women. The qualitative findings are reported as thematic summaries. Finally, the data were collected in a single week and cannot show seasonal variation.

## Conclusions

Psychological distress affects about one in ten pregnant and recently delivered women in the surveyed areas of Kaduna State and is unequally distributed, with the heaviest burden in the southern zone, in rural communities and in the poorest households. Birth-related trauma symptoms affect a smaller but appreciable number of women and accompany higher distress. Perceived social support was associated with less distress, and women described family and spousal support as their main buffers. These findings give the state a baseline for integrating maternal mental health into primary health care and an argument for directing resources to the areas of greatest need. Multivariable and longitudinal analyses are needed to establish which of the observed associations are independent and which are open to intervention.

## Data Availability

Data cannot be shared publicly because they contain sensitive personal health information, including information on mental health, pregnancy loss and domestic violence, about participants who include minors aged 15 to 17 years. De-identified data are available on request from the Health Research Ethics Committee, Kaduna State Ministry of Health, Kaduna, Nigeria, for researchers who meet the criteria for access to confidential data.

## Supporting information

**S1 Checklist. STROBE checklist for cross-sectional studies.**

## Acknowledgments

We thank the women who took part in the survey and the focus group discussions, and the primary health care workers, community leaders, interviewers and facilitators who supported recruitment and data collection.

